# Risk Factors of Endophthalmitis Following Intravitreal Injection: Analysis of 435,092 Injections

**DOI:** 10.64898/2026.12.22.26371241

**Authors:** Chase Miller, Domenica Marino, Zachary Fine, Maide Seyhan, Anas Bakdalieh, Thomas W. Kramer, John Utrup, Camari Griffin, Taylor Nash, Nicholas Thompson, Savannah Hensley, Alexander Miller, David G. Miller

**Affiliations:** Retina Associates of Cleveland, Inc, Beachwood, Ohio; Department of Ophthalmology, Nazareth Hospital, Philadelphia, Pennsylvania; Northeast Ohio Medical University, Rootstown, Ohio; Department of Ophthalmology, University of Iowa Healthcare, Iowa City, Iowa; Case Western Reserve University School of Medicine, Cleveland, Ohio; Lincoln Memorial University-DeBusk College of Osteopathic Medicine, Knoxville, Tennessee

**Keywords:** endophthalmitis, intravitreal injection, prefilled syringe, aflibercept, physician masking, anti-VEGF

## Abstract

**Purpose:** To evaluate procedural, patient-level, and pharmaceutical risk factors for endophthalmitis after intravitreal injection in a large single-center cohort.

**Methods:** Retrospective cohort study of all intravitreal injections at a multiphysician retina practice from January 2020 through October 2025. Incidence was compared by physician masking, lid speculum use, physician, cumulative injection count, retinal diagnosis, prior pars plana vitrectomy (PPV), agent, and preparation type (prefilled syringe vs vial). Microbiology and visual acuity (VA) outcomes were summarized.

**Results:** Among 435,092 injections, 185 endophthalmitis cases occurred (4.3 per 10,000 injections; 1 in 2,352). Incidence did not differ by physician masking (0.041% vs 0.044%; P = .71), lid speculum use, or cumulative injection count. Prefilled syringes had a lower rate than vials (0.037% vs 0.056%; P = .008). Rates were elevated for triamcinolone (0.55%), dexamethasone implant (0.13%), and aflibercept 8 mg (0.085%). Prior PPV was overrepresented among cases (9.2% vs 4.8% of injected eyes; P = .005). Coagulase-negative staphylococci predominated (n = 34); Streptococcus (n = 14) presented earliest (2.3 vs 4.3 days; P = .001) and had the worst 90-day VA (mean logMAR 1.83). Of 164 eyes with paired data, 97 (59.1%) returned to within 3 lines of pre-injection VA.

**Conclusions:** In this large single-center cohort, endophthalmitis risk was largely insensitive to procedural and patient-level factors but varied with drug preparation type and agent class. The lower rate with prefilled syringes identifies preparation type as a practical target for risk reduction.

## Introduction

Intravitreal injection is the most frequently performed intraocular procedure worldwide, delivered several million times annually for neovascular age-related macular degeneration (AMD), diabetic macular edema, retinal vein occlusion, geographic atrophy, and other indications.^1,2^ Post-injection endophthalmitis remains its most feared complication and can cause irreversible vision loss within days.^3,4^

Reported per-injection endophthalmitis rates range from below 0.01% to approximately 0.09%, with substantial heterogeneity in study size, case ascertainment, and case definition.^1-6^ As injection volumes have grown, attention has shifted from baseline incidence toward modifiable and nonmodifiable risk factors.^7^ Candidate variables span procedural (lid speculum use, physician masking, antiseptic preparation, physician),^8-12^ patient-level (retinal diagnosis, prior PPV, cumulative injection history),^13^ pharmaceutical (agent class, preparation type),^14-17^ and microbiologic domains.^18,19^ Most reported associations have been modest or inconsistent, and few cohorts are large enough to evaluate several domains at once.

We examined a high-volume retina practice to evaluate procedural, patient, pharmaceutical, and microbiologic predictors of endophthalmitis within one framework, with particular attention to whether drug preparation type (prefilled syringe vs vial) represents a modifiable risk factor.

## Methods

### Design, Setting, and Case Ascertainment

This retrospective cohort study was conducted at Retina Associates of Cleveland, Inc, a tertiary multiphysician retina practice in Northeast Ohio, from January 1, 2020, through October 31, 2025. The Sterling Institutional Review Board (IRB ID: 15700-AMiller01) reviewed the study and determined it to be exempt from further IRB review. Informed consent was not required because the study involved retrospective analysis of deidentified patient data. The study was conducted in accordance with the Declaration of Helsinki and the Health Insurance Portability and Accountability Act and followed the Strengthening the Reporting of Observational Studies in Epidemiology (STROBE) reporting guideline.

Injections were identified through the practice drug-inventory system and cross-validated against the practice-management system and institutional analytics platform. Endophthalmitis cases were identified from the practice quality-and-safety logs and cross-validated against the electronic health record. Cases were defined as eyes presenting within 14 days of an intravitreal injection with clinical findings consistent with infectious endophthalmitis and treated with vitreous tap and intravitreal antibiotics and/or PPV. Both culture-positive cases and culture-negative cases treated as endophthalmitis at the managing physician’s discretion were included.

### Variables and Denominators

For each case we collected demographics; retinal diagnosis; drug and preparation type; physician; injection and diagnosis dates; prior injection count; prior PPV status; lens status; anesthesia type; microbiologic sampling and organisms; and VA at the visit before the causative injection, at presentation, and at approximately 90 days. Snellen VA was converted to logMAR, with off-chart values assigned standard equivalents (counting fingers 1.98, hand motion 2.28, light perception 2.70, no light perception 3.00). Practice-wide denominators stratified by year, drug, preparation type, diagnosis, and physician were obtained from the analytics platform; masking and speculum practice were tabulated retrospectively from physician practice patterns. The year-by-year total of 435,092 injections is the canonical denominator.

### Statistical Analysis

Incidence was expressed per 10,000 injections with exact Poisson 95% CIs. Each agent was compared with the remainder of the cohort by Fisher exact test; masking, preparation type, and each diagnosis category (vs the overall rate) were compared by 2-proportion z test. The prior-PPV proportion among cases was compared by χ^2^ test with a contemporaneous monthly reference sample (May 2025), and the distribution of cumulative prior injections among cases was compared by χ^2^ test with a practice baseline tabulated on the same calendar date in each study year. Physician-level variation was assessed by Poisson regression and a funnel plot with exact 95% and 99% control limits. The physician-level analysis was restricted to the 13 physicians who practiced throughout the study period (174 cases); physicians who joined or left during the study were included in all other analyses. Time to presentation was compared by Mann-Whitney U test, within-eye VA change by paired t test, and 90-day VA across organism groups by analysis of variance. Return to baseline was defined as 90-day VA within a given number of logMAR lines (0.1 logMAR per line) of pre-injection VA. Tests were 2-sided with α = .05 and were not adjusted for multiple comparisons. Analyses used R version 4.5.2 (R Foundation for Statistical Computing) and Python version 3.10 (Python Software Foundation). Claude Opus 5.5 (Anthropic) was used to assist with statistical computations and preparation of tables and figures; all outputs were checked by the authors.

## Results

### Incidence

Among 435,092 injections, 185 endophthalmitis cases occurred (4.3 per 10,000 injections; 95% CI, 3.7-4.9; 1 in 2,352) (Figure 1). Annual volume rose from 55,534 in 2020 to 94,147 in 2024. No physician fell outside the 99% control limits in any year or in aggregate; in aggregate, 2 physicians had rates above and 1 below the practice rate at P < .05 without adjustment for multiple comparisons (Figure 2).

**Figure 1.**
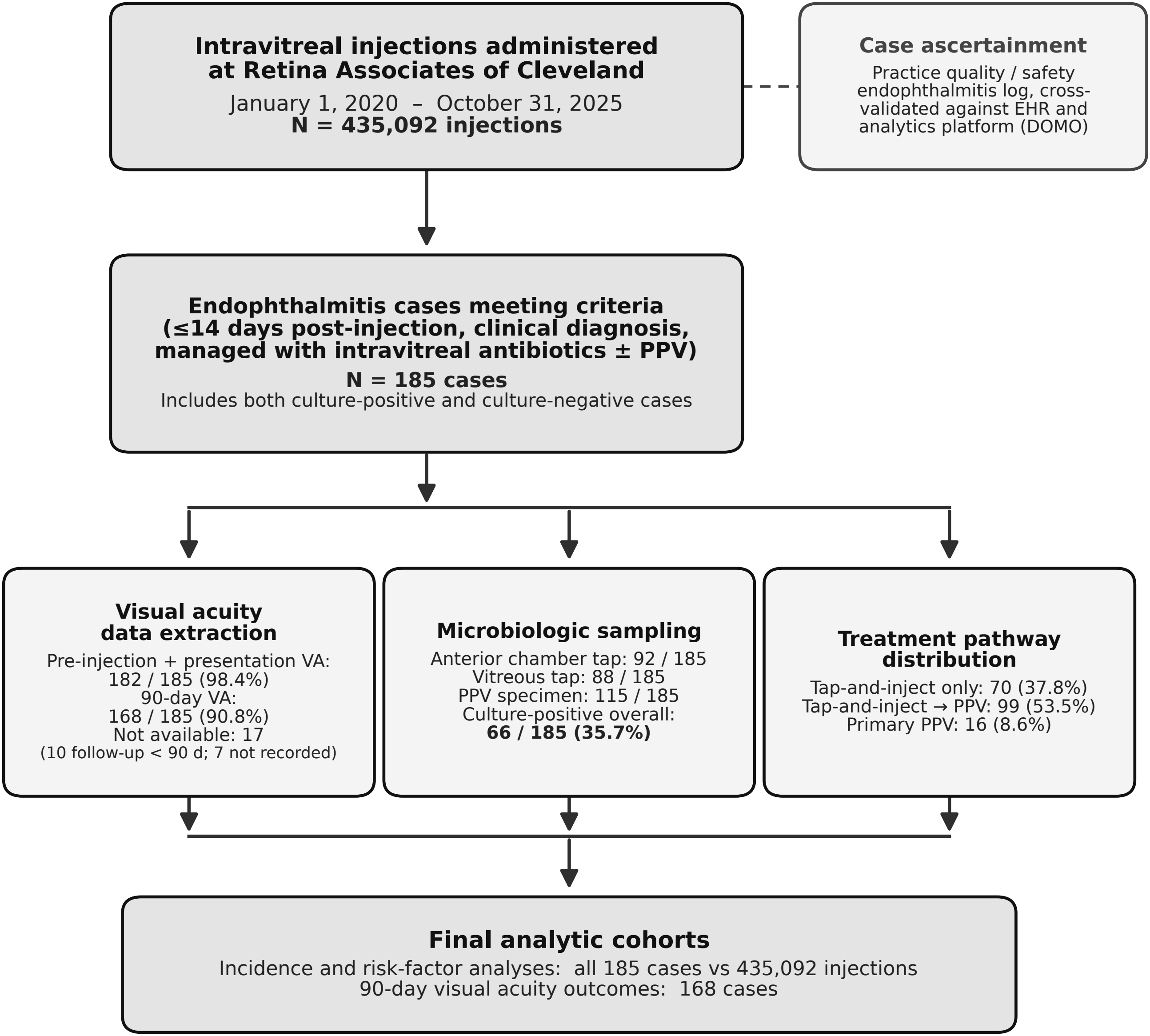
STROBE flow diagram of case ascertainment, exposures, and outcomes.

**Figure 2.**
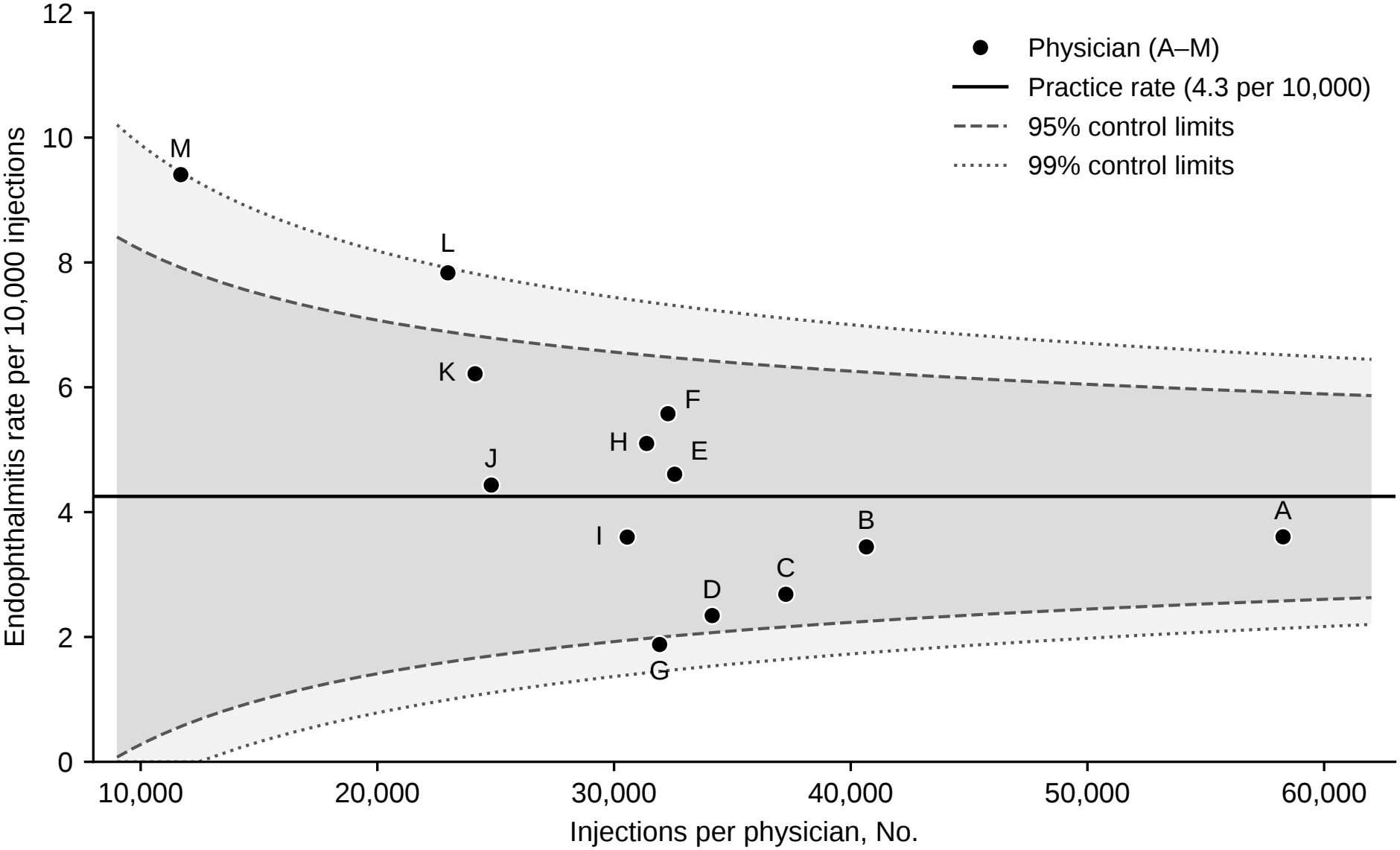
Physician-level funnel plot of endophthalmitis rates with 95% and 99% exact Poisson control limits. Only the 13 physicians who practiced throughout the study period (2020-2025) are shown (174 cases); 5 physicians who joined or left during the study are excluded. The horizontal line indicates the practice-wide rate (4.3 per 10,000 injections). Physicians are de-identified (A through M).

### Procedural and Patient-Level Factors

Incidence did not differ between 10 physicians who masked and 8 who did not (0.041% vs 0.044%; P = .71). Lid speculum use, assessed in 2024 and 2025, showed no association in either year (2024: 0.057% with vs 0.045% without; P = .56; 2025: 0.044% vs 0.060%; P = .41), with inconsistent direction. Anesthesia was topical in 163 cases (88.1%) and subconjunctival in 14 (7.6%); no practice-wide denominator was available. Cumulative prior injections did not predict risk (mean, 27.8 among cases vs 27.0 practice baseline; χ^2^8 = 11.69; P = .17), and eyes with more than 40 prior injections showed no excess risk.

Among diagnoses, only retinal vein occlusion showed an elevated rate (30 of 48,620; 0.062%; P = .04); wet AMD, diabetic retinopathy/diabetic macular edema, dry AMD, and other indications did not differ from the overall rate. Four of the 30 retinal vein occlusion cases (13.3%) followed a dexamethasone implant, which accounted for 1.72% of injections practice-wide; excluding these cases rendered the retinal vein occlusion signal nonsignificant (P = .08-.21 across plausible denominators).

Seventeen of 185 cases (9.2%) occurred in previously vitrectomized eyes, compared with 405 of 8,373 injected eyes (4.8%) in the May 2025 reference sample (χ^2^ = 7.80; P = .005).

### Pharmaceutical Factors and Preparation Type

Rates by agent are shown in Table 1. Aflibercept 8 mg vial (0.085%; P < .001), dexamethasone implant (0.13%; P = .002), and triamcinolone (0.55%; P < .001) had higher rates than the remainder of the cohort, and bevacizumab had a lower rate (0.030%; P = .02). Pooled by preparation type, prefilled syringes had a significantly lower rate than vials (118 of 315,615 [0.037%] vs 67 of 119,477 [0.056%]; P = .008), a relative reduction of approximately one-third.

**Table 1.** Endophthalmitis Incidence by Intravitreal Agent and Preparation Type.

| **Agent** | **Injections, No.** | **Cases, No.** | **Incidence, %** | **P value<sup>a</sup>** |
|---|---|---|---|---|
| Bevacizumab | 100,857 | 30 | 0.0297 | .02 |
| Brolucizumab, vial | 4,315 | 3 | 0.0695 | .44 |
| Brolucizumab, PFS | 858 | 0 | 0 | >.99 |
| Aflibercept 2 mg, PFS | 178,422 | 71 | 0.0398 | .50 |
| Aflibercept 2 mg, vial | 27,421 | 11 | 0.0401 | >.99 |
| Aflibercept 8 mg, vial | 34,174 | 29 | 0.0849 | <.001 |
| Ranibizumab 0.5/0.3 mg | 14,005 | 2 | 0.0143 | .14 |
| Faricimab, PFS | 12,178 | 5 | 0.0411 | >.99 |
| Faricimab, vial | 21,947 | 9 | 0.0410 | >.99 |
| Pegcetacoplan | 29,597 | 9 | 0.0304 | .38 |
| Dexamethasone implant | 7,489 | 10 | 0.1335 | .002 |
| Triamcinolone acetonide | 907 | 5 | 0.5513 | <.001 |
| **PFS preparations, pooled** | **315,615** | **118** | **0.0374** | **.008<sup>b</sup>** |
| **Vial preparations, pooled** | **119,477** | **67** | **0.0561** | **Reference** |

Abbreviation: PFS, prefilled syringe.
<sup>a</sup> Fisher exact test of each agent vs the remainder of the cohort.
<sup>b</sup> Two-proportion z test, PFS vs vial.
Seven other low-volume products with no cases (2,922 injections: 2 fluocinolone acetonide implants, avacincaptad pegol, ranibizumab-nuna, ranibizumab-eqrn, and 2 ranibizumab vial forms) are not listed, and 1 case involved an investigational agent. Listed rows total 432,170 injections and 184 cases; pooled rows include all 435,092 injections and 185 cases.

### Microbiology and Treatment

Culture yield by sampling method is shown in Table 2. A vitreous sample was obtained in 88 cases (47.6%; 21 [23.9%] culture-positive), anterior chamber tap was performed in 92 (49.7%; 11 [12.0%] positive), and PPV specimens were obtained in 115 (62.2%; 40 [34.8%] positive). Overall, 66 of 185 cases (35.7%) were culture-positive. Coagulase-negative staphylococci predominated (n = 34, including *Staphylococcus epidermidis* in 23), followed by *Streptococcus* species (n = 14; most commonly *Streptococcus mitis/oralis* and *Streptococcus salivarius*) and *Staphylococcus aureus* (n = 3).

**Table 2.** Diagnostic Sampling and Culture Yield.

| **Sampling method** | **Cases sampled, No./total (%)** | **Culture-positive, No./total (%)** |
|---|---|---|
| Anterior chamber tap | 92/185 (49.7) | 11/92 (12.0) |
| Vitreous tap, sample obtained<sup>a</sup> | 88/185 (47.6) | 21/88 (23.9) |
| Pars plana vitrectomy specimen | 115/185 (62.2) | 40/115 (34.8) |
| Any positive culture | NA | 66/185 (35.7) |

Abbreviation: NA, not applicable.
<sup>a</sup> Vitreous tap was attempted in 107 eyes.

Mean (SD) time to presentation was 5.0 (4.8) days. *Streptococcus* presented earliest (2.3 [1.8] days), earlier than coagulase-negative staphylococci (4.3 [2.3] days; P = .001) and other organisms (5.6 [4.8] days; P = .03).

Seventy cases (37.8%) were managed with tap and injection alone, 99 (53.5%) with tap and injection followed by PPV, and 16 (8.6%) with primary PPV. The record did not reliably distinguish PPV performed for inadequate response from planned staged surgery.

### Visual Outcomes

Pre-injection and presentation VA were available for 182 eyes (98.4%) and 90-day VA for 168 (90.8%). Ninety-day VA was unavailable for 17 eyes: follow-up ended before 90 days in 10, and VA was not recorded in 7. Mean (SD) logMAR VA was 0.50 (0.49) before injection, 1.79 (0.77) at presentation, and 0.94 (0.78) at 90 days (Table 3); at 90 days, 28.3% of eyes were 20/40 or better and 32.5% worse than 20/200. Among 164 eyes with both pre-injection and 90-day VA, 68 (41.5%) returned to within 1 line of baseline, 97 (59.1%) to within 3 lines, and 47 (28.7%) lost more than 6 lines.

**Table 3.** Visual Acuity by Causative Organism.

| **Group** | **No.** | **Pre-injection logMAR, mean (SD)** | **Presentation logMAR, mean (SD)** | **90-day logMAR, mean (SD)** |
|---|---|---|---|---|
| **All eyes** | 185 | 0.50 (0.49) | 1.79 (0.77) | 0.94 (0.78) |
| Coagulase-negative staphylococci | 34 | 0.44 (0.37) | 1.79 (0.79) | 0.86 (0.71) |
| Streptococcus species | 14 | 0.51 (0.33) | 2.43 (0.24) | 1.83 (0.67) |
| Other culture-positive<sup>a</sup> | 18 | 0.36 (0.28) | 2.11 (0.45) | 1.27 (0.97) |
| Culture-negative | 119 | 0.53 (0.55) | 1.68 (0.79) | 0.84 (0.72) |

<sup>a</sup> *Staphylococcus aureus*, less common species, and gram-positive cocci on smear.
Off-chart logMAR equivalents: counting fingers 1.98, hand motion 2.28, light perception 2.70, no light perception 3.00. Means computed over eyes with VA recorded at each time point. Between-group 90-day comparison, P < .001 (analysis of variance); excluding Streptococcus, P = .14. Return to baseline (164 eyes with paired pre-injection and 90-day VA): within 1 line, 68 (41.5%); within 3 lines, 97 (59.1%); loss of more than 6 lines, 47 (28.7%).

Ninety-day VA differed by organism (P < .001). Streptococcal eyes had the worst outcomes (mean [SD] logMAR, 1.83 [0.67]; 81.8% worse than 20/200); coagulase-negative staphylococcal, other culture-positive, and culture-negative groups did not differ from one another (P = .14).

## Discussion

In this cohort of 435,092 injections, the principal actionable finding was pharmaceutical: prefilled-syringe preparations carried an endophthalmitis rate approximately one-third lower than vials (0.037% vs 0.056%). This is consistent with evidence implicating vial manipulation, needle exchanges, and additional handling as modifiable contributors to contamination.^16,17^ A 2026 network meta-analysis of 20 observational studies found lower odds of endophthalmitis with manufactured prefilled syringes than with vial preparation (odds ratio, 0.45),^20^ although a multicenter study of the aflibercept transition from vial to prefilled syringe found no significant change,^21^ so the effect likely varies with baseline technique. Our within-practice comparison, drawn from the same physicians, protocols, and period, adds support at a scale few single centers can reach.

Equally informative is what was not associated with risk. Physician masking, lid speculum use, and cumulative injection count each showed no association. These results are concordant with prior work^9-13^ and are reassuring at this scale: with more than 200,000 injections in each masking group, the observed difference was 0.002 percentage points. The absence of a cumulative-injection effect supports the safety of long-term anti-vascular endothelial growth factor therapy.^13^ Antiseptic agent was not captured in our data set; contemporary comparative data show similar endophthalmitis rates with povidone-iodine and aqueous chlorhexidine.^22^

The corticosteroid signals are consistent with prior reports and may reflect local immunosuppression and larger-gauge delivery.^14,15,23^ The modest retinal vein occlusion signal may partly reflect confounding by indication, because steroid-treated eyes were overrepresented in that group. The elevated rate with aflibercept 8 mg warrants cautious interpretation. Real-world intraocular inflammation after aflibercept 8 mg has been reported at approximately 1.4% per injection, well above registration-trial rates,^24-26^ and because severe sterile inflammation can be difficult to distinguish clinically from infection, a clinically based case definition may capture some sterile events. Continued surveillance is warranted.

Prior PPV was associated with approximately double the proportional representation among cases, which is biologically plausible given loss of the vitreous barrier and its antimicrobial constituents.^4,7^ Previously vitrectomized eyes are also more heavily treated and anatomically atypical, so this association may partly reflect those differences; it argues for heightened post-injection counseling rather than withholding treatment.

*Streptococcus* was uncommon (14 of 185 cases) but presented earliest and had the worst visual outcomes, consistent with its known virulence.^18,19^ The oral-flora origin of these organisms has motivated masking and no-talking policies,^8,12,27^ although the absence of a masking effect here and elsewhere tempers that inference.^9-11^ For patients, the return-to-baseline analysis provides a practical prognosis: roughly 6 in 10 eyes recovered to within 3 lines of pre-injection VA, whereas roughly 3 in 10 sustained severe loss.

Registry analyses offer a scale that no single practice can match, but they cannot confirm individual cases. A 2026 IRIS Registry study of 25.8 million injections reported a per-injection rate of 0.052%, higher than ours, and, as in our cohort, higher rates with aflibercept 8 mg and in retinal vein occlusion.^28^ Its cases were identified from diagnosis codes; the registry could not separate bevacizumab from its biosimilars or record light perception and no light perception vision, and the authors noted that culture results may be missing and that sterile inflammation may have been coded as infection.^28^ Separately, the registry’s analytic center found duplicate procedure records in 30.9% of eyes that underwent cataract surgery and implausible reversals of disease stage in 13.6% of eyes with AMD.^29^ Chart review within a single practice, against one drug-inventory denominator, captures preparation type, injector, culture results, and off-chart vision for every case.

### Limitations

This single-center retrospective design limits generalizability. Our case definition included culture-negative eyes treated clinically as endophthalmitis (119 of 185; 64.3%). This reflects real-world practice but raises apparent incidence relative to culture-confirmed series and likely explains why our rate exceeds the lowest contemporary estimates (below 0.01% at one academic center)^6^; a community practice using a similar clinically based definition reported presumed endophthalmitis in 1 in 2,523 povidone-iodine-prepared injections, close to our rate,^22^ and the IRIS Registry analysis reported 0.052%.^28^ Procedural comparisons were nonrandomized and subject to residual confounding. The prior-PPV reference derived from a single month. Drug-specific estimates reflect changing exposure over the period, including the introduction of aflibercept 8 mg and faricimab. Ninety-day VA was available for 90.8% of eyes, and loss to follow-up was likely nonrandom. Analyses were not adjusted for multiple comparisons, and single subgroup signals should be regarded as hypothesis-generating. Anesthesia and antiseptic type could not be analyzed against a practice-wide denominator.

## Conclusions

In more than 435,000 intravitreal injections, endophthalmitis risk was largely insensitive to procedural and patient-level factors but varied with drug preparation type and agent class. Prefilled syringes were associated with a lower rate than vials, whereas masking and speculum use showed no measurable association. Streptococcus, though uncommon, was associated with the worst visual outcomes. These data support the safety of contemporary high-volume injection practice and identify preparation type as a practical target for risk reduction.

## Acknowledgments

The authors thank the clinical and administrative staff of Retina Associates of Cleveland for support of data abstraction and the institutional analytics team for provision of practice-wide injection denominators. We would also like to thank the following individuals for their contributions to this manuscript: Stephanie Chambers, Christian Durny, Peter Robison, Omar Kamhawi, Grace Weaver, Matt Wilneff, Nour Benmayza, Aileen Huang, Casey Scroggins, Hayam Alammari, Ronain Heath, Claudia Gagliani, and Zachary Miller.

## Author Contributions

**Concept and Design:** C. Miller, A. Miller, D. G. Miller

**Acquisition, Analysis, or Interpretation of Data:** C. Miller, Marino, Fine, Seyhan, Bakdalieh, Kramer, Utrup, Griffin, Nash, Thompson, Hensley, A. Miller, D.G. Miller

**Drafting of the Manuscript:** C. Miller, D. G. Miller

**Critical Review of the Manuscript for Important Intellectual Content:** C. Miller, Marino, Fine, Seyhan, Bakdalieh, Kramer, Utrup, Griffin, Nash, Thompson, Hensley, A. Miller, D.G. Miller

**Use of AI:** The authors used Claude Opus 5.5 (Anthropic) between June and December 2026 to assist with revising and editing text throughout the manuscript, checking numerical consistency, and searching the literature. The authors reviewed and verified all content and take full responsibility for the manuscript.

**Meeting Presentation:** Portions of these data were presented at the Association for Research in Vision and Ophthalmology (ARVO) Annual Meeting; May 3-7, 2026; Denver, Colorado.

## Statements and Declarations

### Ethical Considerations

The Sterling Institutional Review Board (IRB ID: 15700-AMiller01) reviewed the study and determined it to be exempt from further IRB review.

### Consent to Participate

Informed consent was not required because the study involved retrospective analysis of deidentified patient data.

### Consent for Publication

Not applicable.

### Data Availability

Deidentified data are available from the corresponding author on reasonable request, subject to institutional review board approval.

